# Improving representativeness of real-world data through inverse probability of enrolment weighting: an application in the Alzheimer’s Registry Netherlands

**DOI:** 10.64898/2026.12.17.26370717

**Authors:** P.J. van der Veere, B.N. Baak, S.M. van der Landen, H.F.M. Rhodius-Meester, J. Hoogland, E.G.B. Vijverberg, W.M. van der Flier, J. Berkhof, C. de Boer

## Abstract

**Background:** Registry and cohort data are frequently used in dementia research, but generalisability of findings is not self-evident.

**Objectives:** This study developed weights to improve the representativeness of the Alzheimer’s Registry Netherlands (ARN), a convenience sample of Dutch citizens aged 45 and over.

**Design:** The probability of enrolment in ARN was estimated with binomial regression on demographics and cardiovascular comorbidities. The Dutch population aged 45 and over was represented by nationwide general practitioners’ data from the PHARMO Data Network (PHARMO-DN). Weights were inverse predicted enrolment probabilities.

**Setting:** Population-based registry.

**Participants:** 4,990 ARN participants with data on age, sex, and postal code.

**Measurements:** At baseline, participants reported whether they had visited a physician for memory complaints and their quality of life (QoL) on the EQ-5D-VAS, DEMQOL-U and QOL-AD. Healthcare costs were obtained from Statistics Netherlands.

**Results:** Before weighting, ARN participants were older, more often female (71% vs 51%), more urban, with more hypercholesterolaemia and less chronic kidney disease and hypertension than PHARMO-DN. After weighting, all standardised mean differences were below 0.1, indicating negligible differences. Visiting a physician for memory complaints was associated with 0.59 SD (95% CI: 0.49 to 0.70) to 0.93 SD (95% CI: 0.82 to 1.03) lower QoL scores, and 0.37 SD (95% CI: 0.26 to 0.48) higher healthcare costs. These associations were similar after weighting.

**Conclusions:** Weighting improved the representativeness of ARN, illustrating a method to improve the generalisability of cohort and registry findings. The stability of the QoL associations suggests these are robust to selective enrolment.

## 1. Introduction

Dementia is a leading cause of disability and reduced quality of life (QoL) and its prevalence is set to increase with an ageing population.^1, 2^ Data from registries or cohorts are essential to investigate risk factors, protective factors, and clinical characteristics of Alzheimer’s disease and other causes of dementia as they capture real-world practices.^3^ Understanding if these data are representative of the target patient or general population is key to enable translation of research results to clinical practice or population level health interventions. Representativeness of the population can be an aim in the study design, for example by using a birth cohort or randomly selecting participants from a list of addresses.^4^ However, these study designs are increasingly affected by low and selective response rates, reducing their effectiveness.^4^ Additionally, they are costly to use. Hence, cohorts and registries focused on dementia frequently use volunteer or convenience sampling,^5, 6^ with the people enrolling often being healthier than those who do not enrol.^7^ This selective enrolment can alter population descriptives, such as prevalence and incidence. This change in health status and prevalences is exemplified by a lower frequency of cardiovascular comorbidities of participants in self-enrolled cohorts than the general population.^8^ Selective enrolment can also induce spurious associations between exposures and outcomes through collider bias.^9^ Collider bias arises when an analysis is conditioned on a variable that is influenced by both the exposure and the outcome. Restricting an analysis to those who are enrolled is a form of conditioning, which can thus induce collider bias when enrolment is associated with the exposure and the outcome. While multiple statistical methods have been developed in the field of survey statistics to correct for selective enrolment,^4, 10, 11^ they are rarely applied in dementia research.

Pseudo-inclusion weights can correct for selective enrolment and are easy to incorporate in analyses.^10^ These weights are the inverse of the probability of enrolling in a study. This probability is generally estimated with a regression model that includes covariates associated with enrolment that were measured in both the study and a representative sample from the target population. Participants from groups that are underrepresented in the study relative to the target population have a low probability of enrolment and therefore receive higher weights. Likewise, participants from overrepresented groups receive lower weights. This aligns the weighted distribution of variables used to estimate the probability of enrolment with the distribution observed in the target population. The weighted distribution of variables that were not included in the estimation of the probability of enrolment can also change when they are associated with the variables that were used to estimate the probability of enrolment. Weighting changes population descriptives, such as means or prevalences, more than associations estimated with regression models. This is because the latter can adjust for variables associated with enrolment. Weighting can still change regression estimates in various situations, including model misspecification.

The Alzheimer’s Registry Netherlands (ARN) is an ongoing platform-based data collection that aims to study the trajectory of Alzheimer’s disease and other causes of dementia.^12^ The registry contains participant-reported outcome measures (PROMs), such as QoL, and links with existing sources of real-world data including healthcare utilisation. Patient-reported outcomes are of increasing interest as endpoints in Alzheimer’s disease trials,^13^ and healthcare utilisation is frequently used in policy and economic evaluations. All Dutch citizens aged 45 years and over are eligible for the registry. Through campaigns on television and social media, and via multiple existing brain health registries and samples, participants were asked to enrol. This self-selection resulted in an overrepresentation of women and those with higher education.^12^ We aimed to improve the representativeness of the Alzheimer’s Registry Netherlands for the Dutch population with respect to demographic characteristics and cardiovascular comorbidities by estimating weights. The cardiovascular comorbidities served as indicators of participants’ health status. We illustrated the effect of the improved representativeness of the registry on associations with the main exposure of interest in the registry, memory complaints, and outcomes of interest, quality of life and healthcare utilisation.

## 2. Methods

### 2.1 Study population

From the ARN, formerly known as the ABOARD cohort, 11,843 participants enrolled between the registry’s inception in September 2022 and 19 September 2025. Of those, 11,664 consented for their data to be linked to other data sources, provided age and sex information, and were between 45 and 94 years old (Figure 1). Participants provided information on their demographics, medical history and QoL. Collection of participants’ postal codes was added in March 2023 and was available in 4,990 (43%) participants.

**Figure 1:**
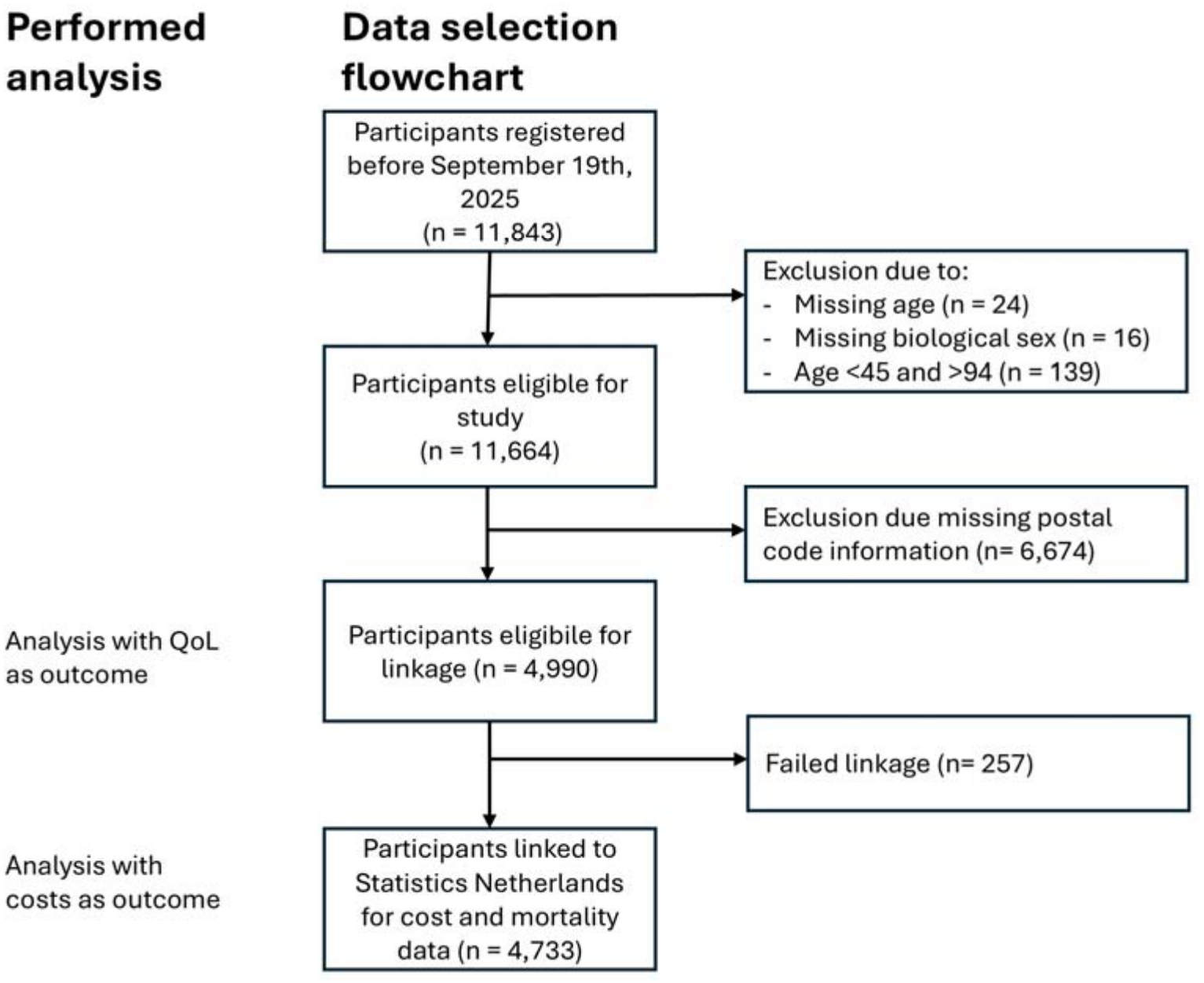
Data selection flowchart

For participants with postal code information, record-linkage was requested at Statistics Netherlands (Centraal Bureau voor Statistiek) to retrieve information on mortality and healthcare cost. Linkage was successful in 4,733 (95%) participants.

### 2.2 Exposures

At enrolment, participants reported whether they had visited a physician for memory complaints in the last year. Further medical history was assessed through a questionnaire of the Lifestyle for Brain Health (LIBRA) items.^14^ From the LIBRA, information was extracted on self-reported lifetime occurrence of cerebrovascular disease (CVD; including heart attack, angina pectoris, heart failure, stroke and transient ischemic attack), chronic kidney disease (CKD), diabetes, hypertension, and hypercholesterolaemia.

Based on participants’ postal code, their socio-economic status (SES) and the urbanisation of their living area were determined. An indicator of the neighbourhood SES per postal code was published by Statistics Netherlands in 2021 based on the inhabitants’ education, wealth, and recent employment history.^15^ Statistics Netherlands also published the level of urbanisation per postal code in 2021, grouped into five levels of urbanisation: not, lightly, moderately, highly, very highly.^16, 17^

### 2.3 Outcomes

The participants self-reported QoL was measured using three questionnaires: the EQ-5D-3L, Dementia-Related Quality of Life Utility (DEMQOL-U) and Quality of Life in Alzheimer’s Disease (QOL-AD). The EQ-5D-3L is a generic QoL questionnaire from which utility scores were calculated with Dutch reference scores.^18^ It also contains a visual analogue scale (VAS) for overall health ranging from zero to one hundred. The DEMQOL-U and QOL-AD are QoL measures more specific to dementia. DEMQOL-U is a five-item questionnaire, with scores ranging from five to twenty, higher scores indicating higher QoL.^19^ From the DEMQOL-U, utility scores were calculated using British references scores.^20^ QOL-AD is a thirteen-item questionnaire, with scores ranging from thirteen to fifty-two, higher scores indicating higher QoL.^21^

For the participants linked to Statistics Netherlands, mortality data were available until 1 January 2026, as well as healthcare costs reimbursed under the health insurance act (Zorgverzekeringswet). Healthcare costs serve as a proxy for healthcare utilisation. Healthcare costs were calculated for 2024, the most recent year for which costs were available at the time of analysis.

### 2.4 pharmo Data Network

To calculate pseudo-inclusion weights for ARN, data are needed on the distribution of variables in the Dutch population. We extracted this information from the general practitioner data of the PHARMO Data Network (PHARMO-DN), a nationwide representative data source that covers approximately 20% of the Dutch population.^22^ We used data of 2,172,127 people who were alive in 2021 and aged between 45 and 94. We cross-tabulated these people by age (five-year bands), sex, neighbourhood SES (deciles), level of urbanisation, and the lifetime registration of CVD, CKD, diabetes, hypertension, and hypercholesterolaemia. In line with PHARMO’s small cell policy, cells with fewer than five individuals could not be disclosed and were set to zero (0.7% of eligible PHARMO-DN participants). See Supplemental Table 1 for the International Classification of Primary Care codes and medications used to define the cardiovascular comorbidities. We assumed that all ARN participants were part of the PHARMO-DN.

### 2.5 Statistical analysis

#### 2.5.1 Imputing missing data

There was partial missingness regarding having visited a physician for memory complaints (n = 2, <1%), the self-reported cardiovascular comorbidities (n = 1,717 [34%] to n = 2,456 [49%]) and QoL measures (n = 1,832 [37%] to n = 2,608 [52%]; see supplemental table 2). Missing values were imputed with Multiple Imputation by Chained Equations.^23^ Variables used in the identification of donors were selected based on a minimal correlation of 0.1 with the variable being imputed. Information on how participants learned about the ARN was included in all imputation models. The distribution of imputed values and convergence were assessed visually. Parameter estimates were pooled across the imputation sets.

#### 2.5.2 Calculating pseudo-inclusion weights

We used binomial regression to model the odds of enrolling in ARN (yes vs no) as a function of the demographics and cardiovascular comorbidities. The model terms included all demographics (age in five-year bands, sex, SES deciles, and urbanisation levels), cardiovascular comorbidities (CVD, CKD, diabetes, hypertension, hypercholesterolaemia), and the two-way interactions between these variables. Ridge penalisation with localised shrinkage was applied to two groups of parameters: 1) the demographic and cardiovascular variables, and 2) the two-way interactions between the demographic and cardiovascular variables.^24^ With this model, the probability of enrolment was predicted for each ARN participant, and the pseudo-inclusion weight was calculated as the inverse of this probability. Weights were normalised so they sum to the number of participants. Coverage of the PHARMO-DN population by the ARN was assessed visually by comparing the probability density curves of the predicted logit-probabilities of enrolment in ARN and PHARMO-DN.

For ease of use of the weights in future research using the ARN, we also constructed a minimum viable alternative correcting only the age and sex distribution, as these variables were available for nearly all participants. The weights were calculated using a binomial regression model of the odds of enrolling in ARN (yes vs no) onto sex, age (five-year bands) and their interactions. Dutch census data from 2024 were used to indicate the age-sex distribution in the Dutch population.^25^ For these weights, only their effect on the age and sex distribution is shown in the supplement.

#### 2.5.3 Determining weight performance

The performance of the weights was assessed by calculating the standardised mean difference (SMD) of demographic and cardiovascular variables between the ARN and the PHARMO-DN, with and without weighting the ARN. An SMD below 0.1 was used as threshold to indicate negligible difference.^26^ As a further validation step, the mean healthcare cost and mortality rate per 1000 person-years in the ARN were calculated before and after applying weighting. The weighted healthcare costs and mortality rates were compared with those of the Dutch population above 45 reported in 2024.^27, 28^

#### 2.5.4 Illustrating the effect of weights

We illustrated the effect of the weights on a number of relevant exposures and outcomes. First, we depicted changes in the distribution of the baseline characteristics. Second, in an analysis of the primary exposure of the ARN, we regressed having visited a physician for memory complaints on an age-sex interaction using a logistic regression model, adjusting for the demographic variables. The cardiovascular comorbidities were not adjusted for as these could be mediators.^3^ Third, in an analysis of the primary outcomes of the ARN, we regressed EQ-5D-VAS, DEMQOL-U scores, and QOL-AD scores on having visited a physician for memory complaints using linear regression models. Additionally, we regressed healthcare costs on having visited a physician for memory complaints using a generalised linear regression model with a gamma distribution and a log-link function. The models of the participant-reported QoL scores and healthcare costs were adjusted for the demographic information and cardiovascular comorbidities. To compare results using the participant-reported QoL scores and healthcare costs as outcomes, the associations were expressed as SMDs. For the participant-reported QoL scores, the regression coefficients were divided the standard deviation of the weighted QoL scores. For the healthcare costs, the model-based marginal difference in mean costs were divided by the standard deviation of the weighted costs. All regression models were estimated with and without applying the weights. Heteroskedasticity robust standard errors were calculated.

#### 2.5.5 Sensitivity analysis

We performed three sensitivity analyses. First, we calculated SMDs before and after weighting within subgroups defined by age (<65 & ≥ 65), sex (male & female), SES (above and below the median), and having visited a physician for memory complaints (yes & no) to explore the performance of the weights in relevant subgroups. For the age, sex, and SES, subgroups were compared to the corresponding subgroup in PHARMO-DN. For the memory complaint subgroup, both ARN subgroups (memory complaints yes & no) were compared to the total PHARMO-DN population as information on the presence of memory complaints was not present in PHARMO-DN. Second, we calculated the weights assuming none of the ARN participants were part of PHARMO-DN instead of assuming all ARN participants were part of PHARMO-DN as in the main analysis. When the study population is not part of the data representing the target population, the weights should be estimated as the inverse of the odds of enrolment instead of the inverse of the probability of enrolment. We calculated the mean absolute difference between the weights calculated based on the assumption that all ARN participants were in PHARMO-DN (inverse probability weights) and that no ARN participants were in PHARMO-DN (inverse odds weights). Third, we repeated the analyses of memory complaints, participant-reported QoL and healthcare costs without covariate adjustment. We compared the effect of weighting on the adjusted and unadjusted associations to assess the extend selective enrolment was accounted for by the covariate adjustment.

R version 4.4.3 was used for the analysis,^29^ with the R-package “mice” for multiple imputation and “mgcv” for ridge regression.^30, 31^

## 3. Results

### 3.1 Baseline characteristics

The unweighted ARN participants were older and more likely to be female compared to those in the PHARMO-DN population, with a mean ± SD age of 65.9 ± 8.5 versus 63.5 ± 12.4, and 71.0% females (n = 3,545) versus 51.0% (1,108,516; Table 1). There were also differences in self-reported prevalence of cardiovascular comorbidities, with a higher prevalence of hypercholesterolaemia in the ARN compared to PHARMO-DN, but a lower prevalence of CKD and hypertension.

**Table 1.**
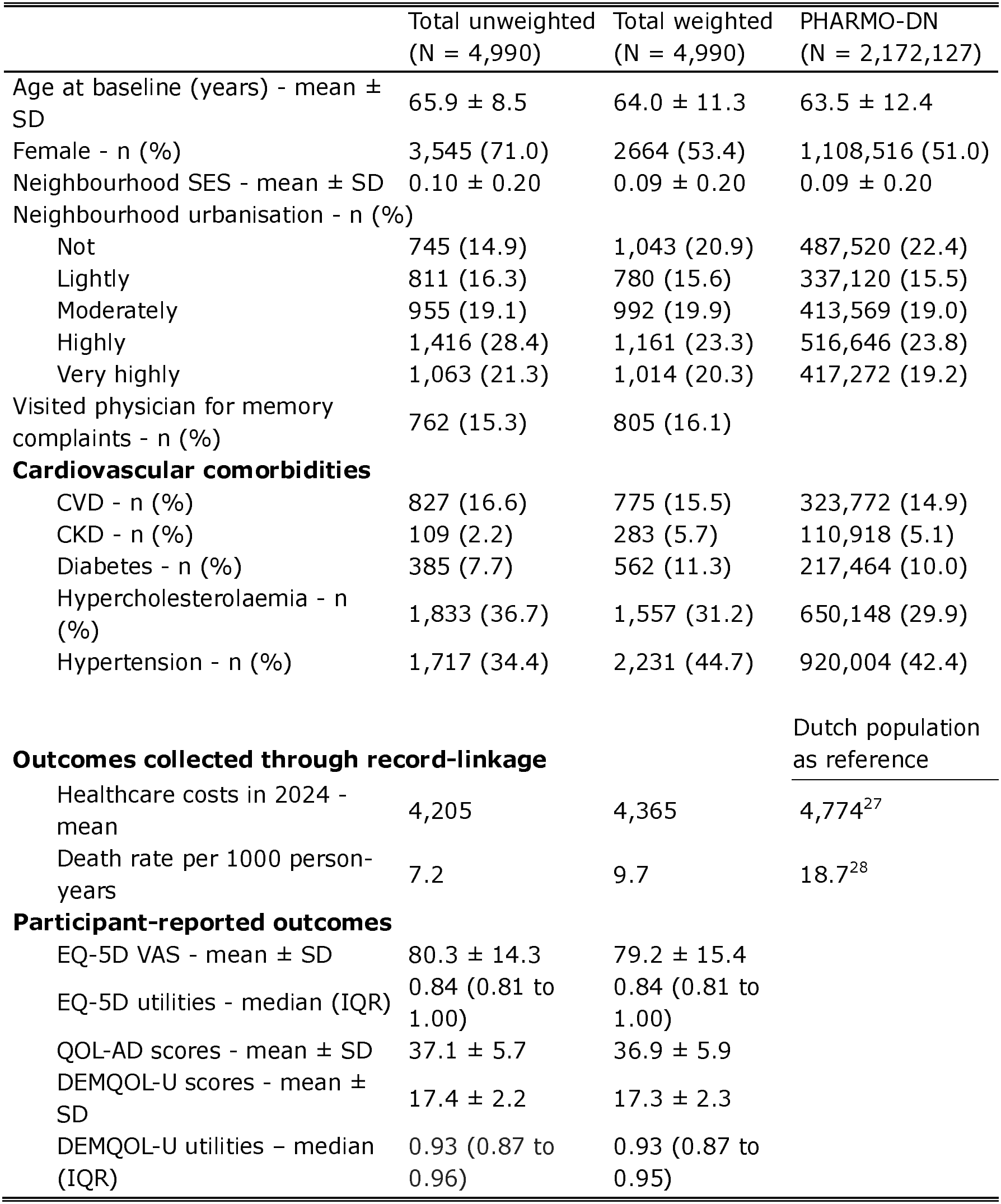
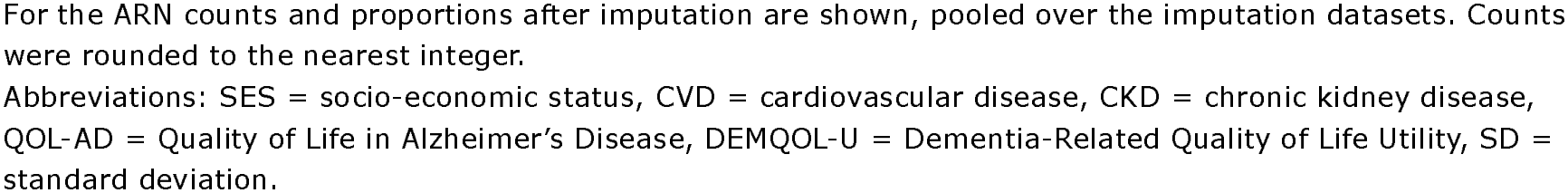
Baseline characteristics.

### 3.2 Weight estimation and assessing performance

The coefficients of the model estimating the probability of enrolling in ARN are displayed in Supplemental Table 3. The ARN covered those in PHARMO-DN with a high predicted probability of enrolment (Supplemental Figure 1). Coverage of those in PHARMO-DN with a lower predicted probability of enrolment was more limited as only 1.6% of ARN had a predicted probability of enrolment below the twentieth percentile of PHARMO-DN. After applying weighting to ARN, the distribution of the predicted probability of enrolment in PHARMO-DN and ARN largely aligned. However, coverage remained incomplete for those in PHARMO-DN with the lowest probability of enrolment.

After applying weighting to ARN, all SMDs of the demographic and cardiovascular comorbidities between ARN and PHARMO-DN fell below 0.1, indicating negligible differences (Figure 2). Applying weighting increased the mortality rate from 7.2 per 1000 person-years to 9.7 per 1000 person-years, while the mean healthcare costs remained similar, changing from €4,205 to €4,365. The weighted healthcare costs and mortality rate remained below Dutch averages of €4,774 and 18.7 per 1000 person-years, respectively.

**Figure 2:**
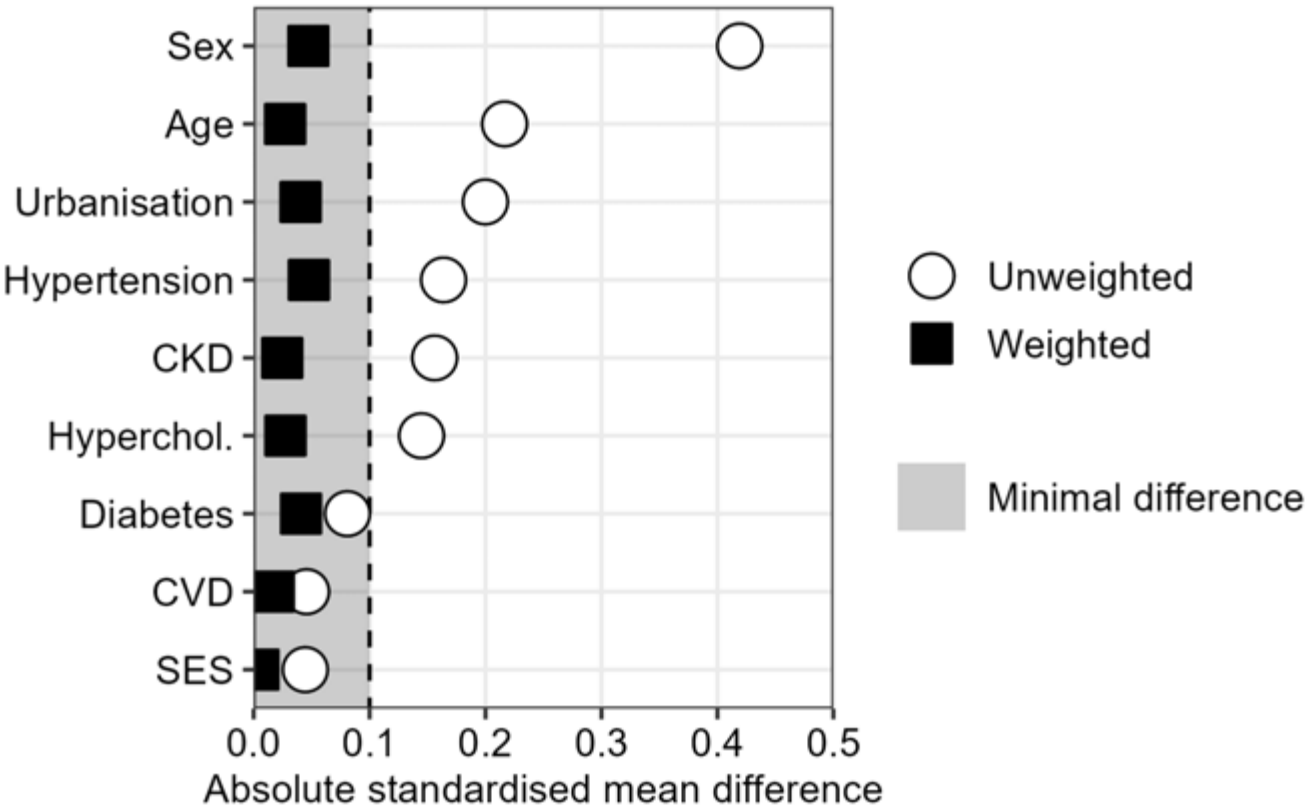
Standardised mean difference in demographics and cardiovascular comorbidities between the ARN and PHARMO-DN population with and without weights. To display the standardised mean difference in urbanisation, the five urbanisation categories were combined into one continuous variable with an approximately uniform distribution. To display the standardised mean difference of age, the five-year age bands were combined into one continuous variable with an approximately normal distribution by imputing the midpoint of each band (e.g. 47.5 for age-band 45 to 50). A standardised mean difference of less than 0.1 is seen as negligible. Variables were ordered by their unweighted difference. Abbreviations: SES = socio-economic status, CVD = cardiovascular disease, CKD = chronic kidney disease, hyperchol. = hypercholesterolaemia

### 3.3 Illustrating effect of weighting

The weighted baseline characteristics of ARN are shown in Table 1. Applying weighting increased the standard deviation of age from 8.5 to 11.3, with a small decrease of the mean age from 65.9 to 64.0 (Figure 3). The proportion of females in ARN decreased from 71.0% to 53.4%. Applying weighting did not meaningfully change the mean participant-reported QoL scores.

**Figure 3:**
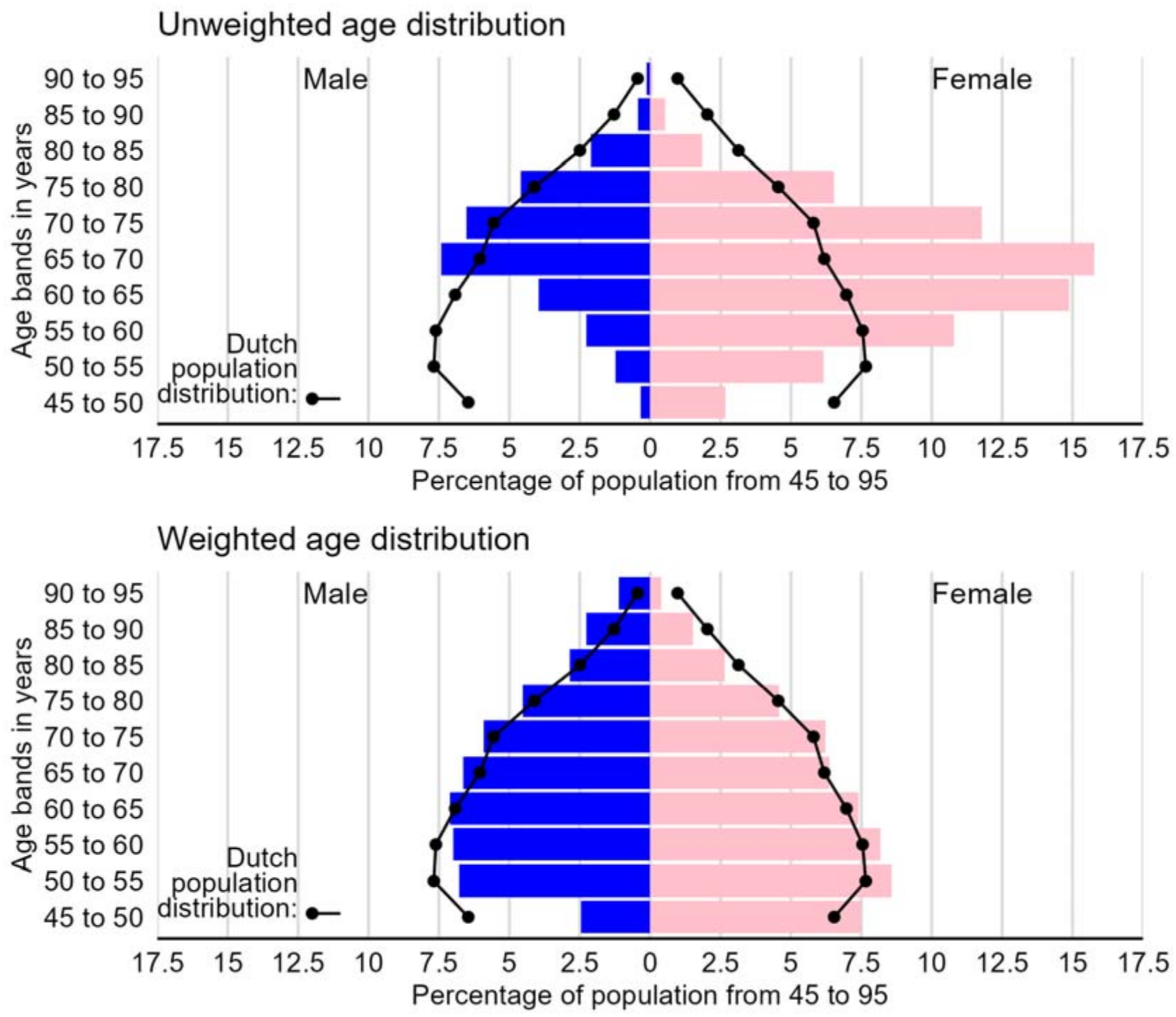
Age distribution for men and women in the ARN before and after applying weights. The age distribution in the Dutch population is shown in the connected dots.

The unweighted association between age and visiting a physician for memory complaints differed by sex (p-interaction= 0.008), with a positive association in women (OR: 1.24 per 10 years; 95% confidence interval [CI]: 1.10 to 1.39) and a null association in men (OR: 0.95 per 10 years; 95% CI: 0.82 to 1.11; Figure 4). The overall association between age and visiting a physician for memory complaints in the unweighted ARN was closer to the association in women than the association in men (OR: 1.12; 95% CI: 1.02 to 1.24). After weighting, the association between age and visiting a physician for memory complaints did not differ significantly by sex (p-interaction = 0.19), with a positive association in women (OR: 1.30 per 10 years; 95% CI: 1.14 to 1.48) and a numerically positive association in men (OR: 1.15 per 10 years; 95% CI: 0.99 to 1.32). The overall association between age and visiting a physician for memory complaints in the weighted ARN was approximately midway between the association in women and men (OR: 1.21; 95% CI: 1.10 to 1.34).

**Figure 4:**
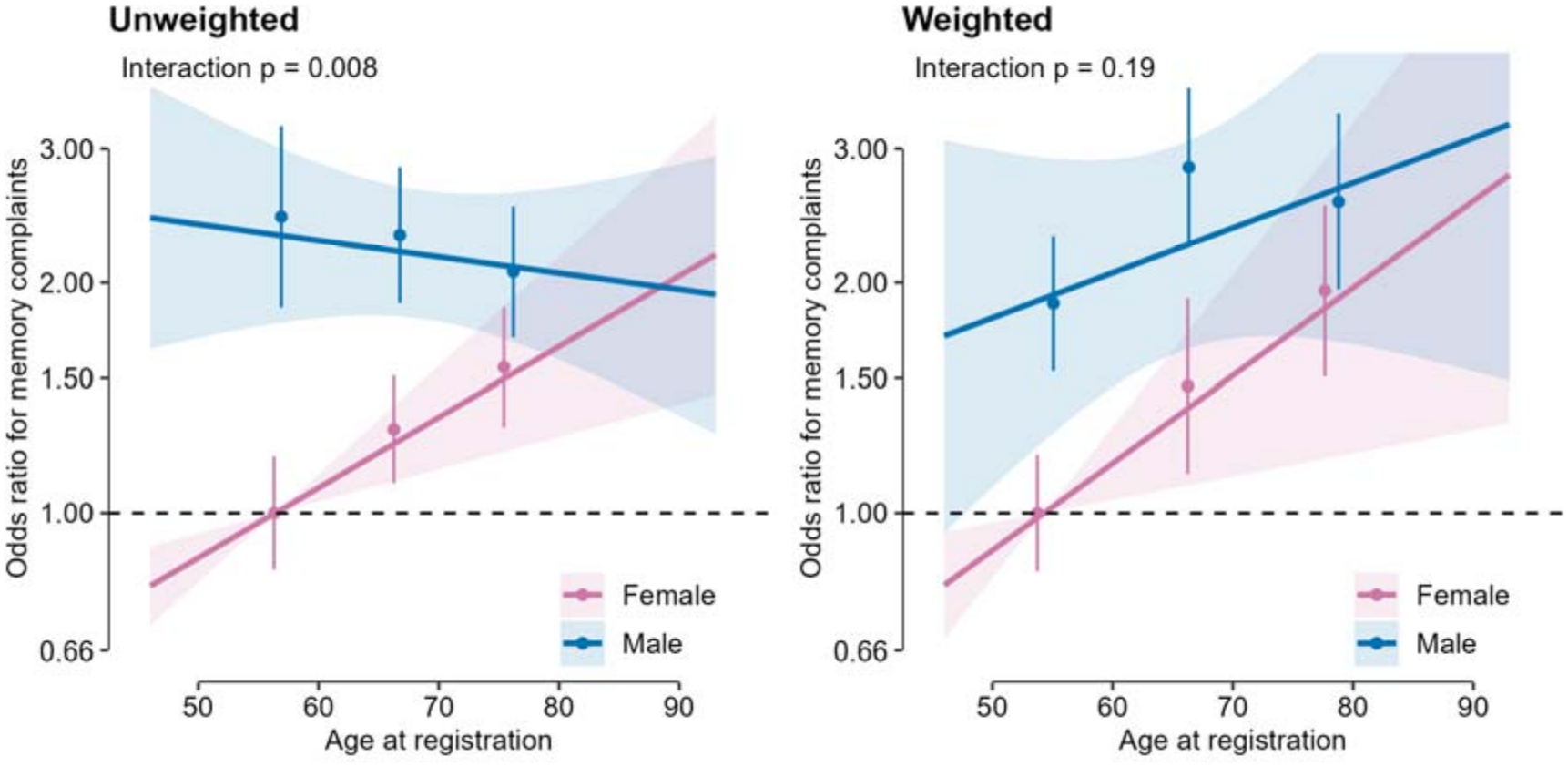
Association between visiting a physician for memory complaints and age stratified by sex. Odds per tertile plotted at the mean age in the category. Continuous lines started at the mean age of lowest tertile in women. Adjusted for covariates. Interaction test shown. Y-axis log transformed.

Before weighting, visiting a physician for memory complaints was associated with lower participant-reported QoL for all utilised scales, with 0.59 SD (95% CI: 0.49 to 0.70) lower EQ-5D-VAS, 0.93 SD (95% CI: 0.82 to 1.03) lower DEMQOL-U, and 0.71 SD (95% CI: 0.59 to 0.83) lower QOL-AD (Figure 5). Applying weighting yielded highly similar associations. Before weighting, visiting a physician for memory complaints was associated with 0.37 SD (95% CI: 0.26 to 0.48) higher healthcare costs. This corresponded to €3,144 (95% CI: €2,190 to €4,098) higher marginal mean healthcare costs. Applying weighting also yielded a highly similar association.

**Figure 5:**
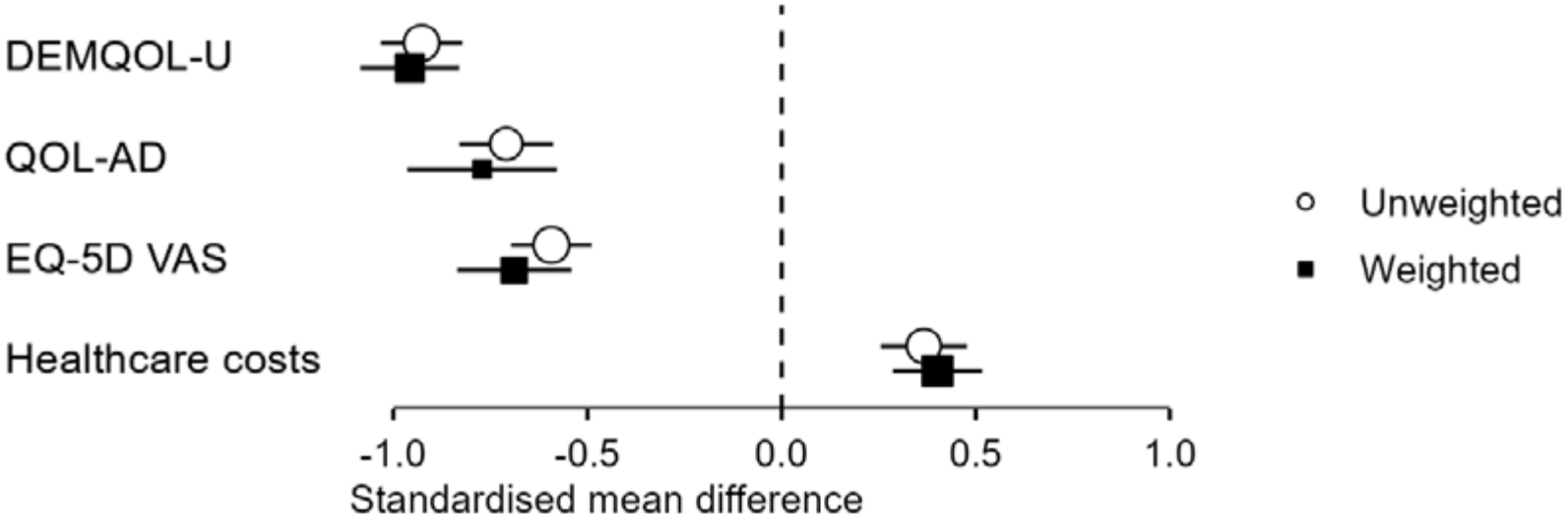
Standardised mean differences in quality of life and healthcare costs between those who visited a physician for memory complaints and those who did not. All regression models were adjusted for the covariates used to construct the weights. The lines indicate the 95% confidence intervals surrounding the point estimates. Standardised mean differences were constructed for the quality-of-life measures by dividing the regression coefficients by the standard deviation of the weighted outcome (DEMQOL-U = 2.30; QOL-AD = 5.95; EQ-5D VAS = 15.38). For the healthcare costs, the marginal mean difference in healthcare costs based on the regression model was divided by the standard deviation of the weighted outcome (healthcare costs = €8,586). The size of the point estimates was scaled to the inverse of the variance. Variables were ordered vertically from highest to lowest point estimate. Abbreviations: DEMQOL-U = Dementia-Related Quality of Life Utility, QOL-AD = Quality of Life in Alzheimer’s Disease.

### 3.4 Sensitivity analysis

Sensitivity analysis demonstrated that the weighted ARN was similar to PHARMO-DN across subgroups defined by age (<65 & ≥ 65), sex (male & female), and SES (above and below the median; Supplemental Figure 2). After weighting, the ARN subgroup who had not visited a physician for memory complaints was similar to the total PHARMO-DN population, while the ARN subgroup who had visited a physician for memory remained dissimilar to the total PHARMO-DN population. In the second sensitivity analysis, we found that the weights were not substantially affected by the assumption that all ARN participants were part of PHARMO-DN. The mean absolute difference between the weights in the main analysis and the weights estimated assuming that none of the ARN participants were part of PHARMO-DN was 0.08, which is equivalent to 0.06 SD of the weights used in the main analysis. In the third sensitivity analysis, weighting changed the unadjusted associations in a similar manner as the adjusted associations (Supplemental Figure 3 and 4). This indicates selective enrolment associated with the weighting variables was not accounted for by covariate adjustment.

## 4. Discussion

In this study, we calculated weights to adjust for differences between a convenience sampled registry (ARN) and general practitioners’ data representative of the Dutch population (PHARMO-DN).^22^ The weights minimised differences in demographics and cardiovascular comorbidities between ARN and PHARMO-DN. After weighting, there was no longer an indication of sex modifying the association between age and memory complaints. Weighting did not change the strong association between memory complaints and lower participant-reported QoL scores, and memory complaints and higher healthcare costs, indicating their robustness. The constructed weights can be applied when outcomes of interest may be confounded by factors driving registry enrolment.

Uncertainty about the generalisability of the results is an often-cited limitation in dementia research. In abstracts submitted to the 2025 Alzheimer’s Association International Conference, data were frequently used from population cohorts, such as the UK Biobank,^32^ Health and Retirement Study,^33^ and the Framingham Heart Study,^34^ and clinical cohorts, such as Alzheimer’s Disease Neuroimaging Initiative (ADNI),^35^ National Alzheimer’s Coordinating Center (NACC),^36^ and the HEAD study.^37^ Recruitment into these population cohorts was done using convenience,^32^ probabilistic,^33^ and combined sampling approaches.^34^ Recruitment into these clinical cohorts was done using convenience sampling.^35-37^ In both the UK Biobank and Health and Retirement studies, weights have been constructed to improve representativeness.^33, 38^ Such weights can only be calculated when there is representative data from the target population, since these are needed to estimate the probability of enrolment. For population cohorts, census data are available almost everywhere to correct the age, sex and geographical distribution. For clinical cohorts, representative data are harder to attain. Examples are the Swedish Dementia Registry and Banque Nationale Alzheimer, which cover all memory clinics in Sweden and France respectively.^39, 40^ To our knowledge, we are the first to use data from a representative primary care data to construct weights for a cohort utilised in dementia research. Our study extends current applications of weighting by showing that weights can also correct the distribution of cardiovascular comorbidities, which are key risk factors for dementia.^3^ Primary care registries exist in multiple regions,^41, 42^ so this approach could be applied to other cohorts.

A representative study population is essential when the aim is to generalise findings to the general population. This not only applies to unadjusted population descriptives, such as prevalence of risk factors or incidence of disease, but also exposure-outcome associations. In convenience samples, enrolment is rarely random and often associated with factors such as age, sex, SES and health status.^8, 43^ When these factors are also associated with your exposure and outcome of interest, the exposure-outcome relationship in the sample becomes distorted by collider bias.^9^ Standard covariate adjustment in regression models can estimate an unbiased exposure-outcome relationship if all variables associated with enrolment are controlled for and the model is correctly specified.^44^ However, the correct model specification is generally unknown. While weighting does not guarantee the correct model specification, it can restore the associations that would be observed in the target population with the same model. This was exemplified by the analysis of age and memory complaints, where the unweighted association was skewed towards the estimate in women due to their overrepresentation. After weighting, men and women were approximately equally represented and the overall association between age and memory complaints therefore fell midway between the estimates in men and women. The absence of effect modification after weighting indicated selective enrolment associated with the variables used to construct the weights was not yet captured by the unweighted model specification.^45^ The degree to which weighting is successful depends on standard model assumptions. Researchers estimating weights to address selective enrolment should be most cognisant of incomplete information on factors associated with enrolment (conditional independence assumption) and inadequate overlap between participants and non-participants (positivity assumption).^46^

The mean participant-reported QoL scores and the association between memory complaints and lower QoL were insensitive to reweighting for demographics and cardiovascular comorbidities. This indicates that these results were likely unaffected by selective enrolment associated with these characteristics. Demographics and cardiovascular comorbidities are more easily measurable aspects of the broader phenomenon of healthy volunteerism.^8, 43^ Therefore, the identified association between memory complaints and lower QoL is likely to generalise to the Dutch population. These findings are also in line with the literature, which has consistently found a lower QoL among those with memory complaints.^47^ We did not have data on the severity of cognitive impairment to further differentiate the reduction in QoL for those with subjective cognitive complaints, mild cognitive impairment or dementia. A meta-analysis of self-reported EQ-5D scores found QoL to be similar across stages of cognitive decline,^48^ though they pooled results of studies including different disease stages, complicating interpretation. Individual studies did identify a lower QoL score in those with more severe cognitive impairment in a French memory clinic population^49^ and Taiwanese population-based sample.^50^ Variation in the eligible participants, culture and measurement method could contribute to differences in results. The ARN will be able to contribute a European population-based perspective in the future. This can form a basis of comparison for studies investigating the effects of interventions targeting cognitive decline on QoL.

One important strength of this study is the use of representative primary care data to inform the intersecting prevalence of multiple cardiovascular comorbidities. This allowed us to account for the high correlation between these diseases, which is not possible with simple age-stratified disease prevalence estimates. A second strength is our validation of the weights with Dutch national reference data on healthcare costs and mortality. The healthcare costs and mortality rate in the registry moved towards the national estimates after weighting, indicating the representativeness of the registry was improved beyond the variables used to construct the weights.

There are three notable limitations to this study. First, there are likely unobserved factors contributing to the enrolment of registry participants, leading to remaining healthy volunteer bias. This was observed in the remaining differences in healthcare costs and mortality rates between the weighted ARN and the population averages. Thus, while our findings of higher healthcare cost among those with memory complaints are supported by the literature,^51, 52^ the generalisability of this finding to the Dutch population remains uncertain. Second, ARN had limited coverage of PHARMO-DN participants with a low probability of enrolment. Therefore, the weighted ARN is unlikely to represent this portion of the population. Third, cardiovascular comorbidities were measured through self-reporting in ARN and based on physician registration in PHARMO-DN, which potentially induced prevalence differences not attributable to selective enrolment.

The weights established in this study can be applied in future research using the ARN when the aim is to make inferences about the general Dutch population. The weights can be adjusted when analysing longitudinal data to correct for selective attrition. Other studies applying this methodology could consider including information on income and education when available to more fully account for sociodemographic differences between their study population and the target population.

## 5. Conclusion

Applying weighting improved the representativeness of the ARN for the Dutch population on demographics and cardiovascular comorbidities. This approach provides a tool to improve the generalisability of study findings when these could be confounded by factors driving enrolment. Applying the weights did not change the strong association between memory complaints and lower participant-reported QoL scores, and higher healthcare costs, showing that the weights can also indicate whether exposure-outcome associations are robust to selective enrolment.

## Data Availability

All data produced in the present study are available upon reasonable request to the authors.

## Ethics statement

The study was approved by the Research and Ethics Board of Amsterdam UMC (METc 2022.0120). All participants provided informed consent.

Results in this paper were based on calculations by the Amsterdam UMC in project number 8632 using non-public microdata from Statistics Netherlands.

## AI statement

During the preparation of this work, the author(s) used Claude as a language editing tool and to write code for the display items. The author(s) reviewed and edited the writing and code as needed and take full responsibility for the content of the published article.

## CRediT statement

Conceptualization: PV, WF, JB, CP; Data curation: CP, BN; Formal analysis: PJV, BN; Funding acquisition: WF, JB; Investigation: PJV, BN; Methodology: PJV, JH, JB; Supervision: JH, WF, JB; Writing – original draft: PV; Writing – review and editing: PV, BN, SM, HRM, JH, EV, MF, JB, CB.

## Acknowledgements

This project was funded by a Personalized Medicine Approach for Alzheimer’s Disease (ABOARD), a public-private partnership receiving funding from ZonMW (#73305095007) and Health∼Holland, Topsector Life Sciences & Health (PPP-allowance; #LSHM20106). More than 30 partners participate in ABOARD (www.aboard-project.nl). ABOARD also receives funding from Edwin Bouw Fonds and Gieskes-Strijbisfonds. Alzheimer Center Amsterdam and Neurochemistry Laboratory Amsterdam UMC have received unrestricted funding from Alzheimer Nederland, Stichting VUmc Fonds, Genootschap tot Steun Alzheimercentrum, Alzheimer Rally, and many others. Commercial partners in consortia or for contract research: Life-MI, Brain Research Center, AVID, Winterlight labs, Nutricia, ADx Neurosciences, Roche AG, Novartis-NL, Philips, Combinostics, Danone-Nutricia, Castor, Neurocast, FujiFilm-Toyama, Quanterix, Eli Lilly, AC-Immune, Axon Neurosciences, BioConnect, Bioorchestra, Brainstorm Therapeutics, Celgene, Cognition Therapeutics, EIP Pharma, Eisai, Fujirebio, Grifols, Instant Nano Biosensors, Merck, Novo Nordisk, PeopleBio, Siemens, Vivoryon. Grant funding: NWO, ZonMW, CVON, EU-JPND, EU-IMI, EU-IHI, Alzheimer Nederland, Hersenstichting, Health∼Holland Top Sector Life Sciences & Health, Stichting Dioraphte, Gieskes Strijbis Fonds, Edwin Bouw Fonds, Pasman stichting, stichting Equilibrio, European Commission (Marie Curie International Training Network), Innovative Medicines Initiatives 3 TR, EPND, National MS Society, Alzheimer Drug Discovery Foundation, Alzheimer Association, The Selfridges Group Foundation.

## Disclosure

P.J. van der Veere, S.M. van der Landen, J. Hoogland, E.G.B. Vijverberg, C. de Boer, and J. Berkhof report no disclosures.

B.N. Baak is an employee of the PHARMO Institute for Drug Outcomes Research; this independent research institute performs financially supported studies for government and related healthcare authorities, and several pharmaceutical companies.

H.F.M. Rhodius-Meester is recipient of the Memorabel Dementia Fellowship 2021 (ZonMw projectnumber 10510022110004) and of the IHI-PROMINENT project (grant agreement No. 101112145). PROMINENT is supported by the Innovative Health Initiative Joint

Undertaking (IHI JU). The JU receives support from the European Union’s Horizon Europe research and innovation programme and COCIR, EFPIA, EuropaBio, MedTech Europe and Vaccines Europe, with Davos Alzheimer’s Collaborative, Combinostics OY., Cambridge Cognition Ltd., C2N Diagnostics LLC, and neotiv GmbH.

W.M. van der Flier: As of 1-11-2025, WF is executive director at Alzheimer Nederland, Amersfoort the Netherlands.

Before 1-11-2025, research programs of Wiesje van der Flier have been funded by ZonMW, NWO, EU-JPND, EU-IHI, Alzheimer Nederland, Hersenstichting CardioVascular Onderzoek Nederland, Health∼Holland, Topsector Life Sciences & Health, stichting Dioraphte, Noaber foundation, Pieter Houbolt Fonds, Gieskes-Strijbis fonds, stichting Equilibrio, Edwin Bouw fonds, Pasman stichting, Philips, Biogen MA Inc, Novartis-NL, Life-MI, AVID, Roche BV, Eli-Lilly-NL, Fujifilm, Eisai, Combinostics. WF is recipient of ABOARD, which is a public-private partnership receiving funding from ZonMW (#73305095007) and Health∼Holland, Topsector Life Sciences & Health (PPP-allowance; #LSHM20106). Before 1-11-2025, WF has been an invited speaker at Biogen MA Inc, Danone, Eisai, WebMD Neurology (Medscape), NovoNordisk, Springer Healthcare, European Brain Council. WF has been consultant to Oxford Health Policy Forum CIC, Roche, Biogen MA Inc, Eisai, Eli-Lilly, Owkin France, Nationale Nederlanden Ventures. WF has participated in advisory boards of Biogen MA Inc, Roche, and Eli Lilly. All funding has been paid to Amsterdam UMC.

2024-2025, WF has been member of the steering committee of phase 3 EVOKE/EVOKE+ studies (NovoNordisk). In 2025, WF has been member of the steering committee of phase 3 Trontinemab study (Roche). All funding has been paid to Amsterdam UMC.

WF was associate editor of Alzheimer, Research & Therapy in 2020/2021. WF was associate editor at Brain 2021-2025.

WF is chair of the Scientific Leadership Group of InRAD.

WF is member of Supervisory Board (Raad van Toezicht) Trimbos Instituut.

