## Supplementary Materials for "Improving representativeness of real-world data through inverse probability of enrolment weighting: an application in the Alzheimer’s Registry Netherlands"

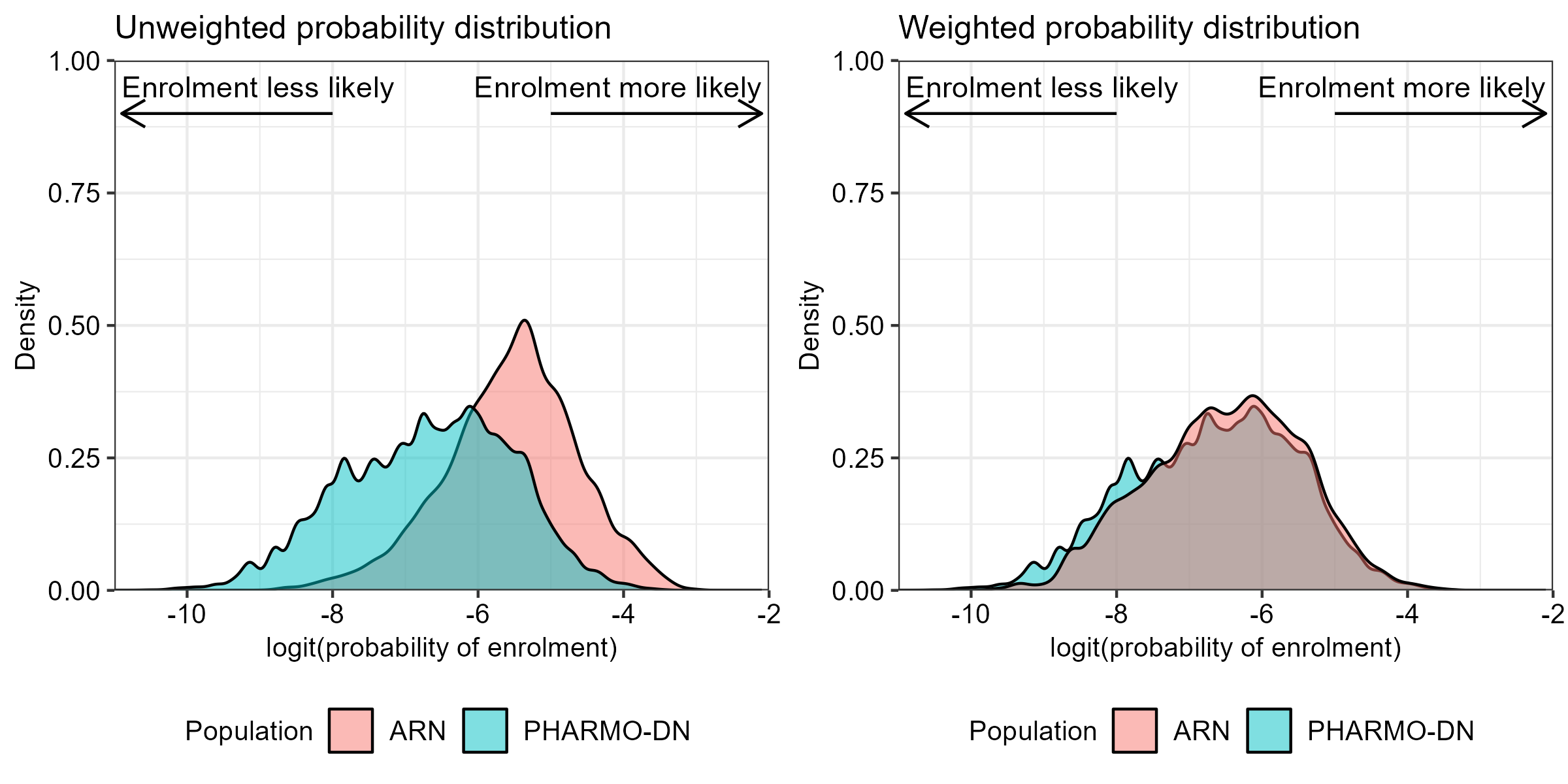

**Supplemental Figure 1**: probability distribution of enrolling in Alzheimer’s Registry Netherlands with and without weighting

The probability of enrolling in ARN was calculated for all imputed dataset to cover the variability in imputed values.

Abbreviations: ARN= Alzheimer’s Registry Netherlands.

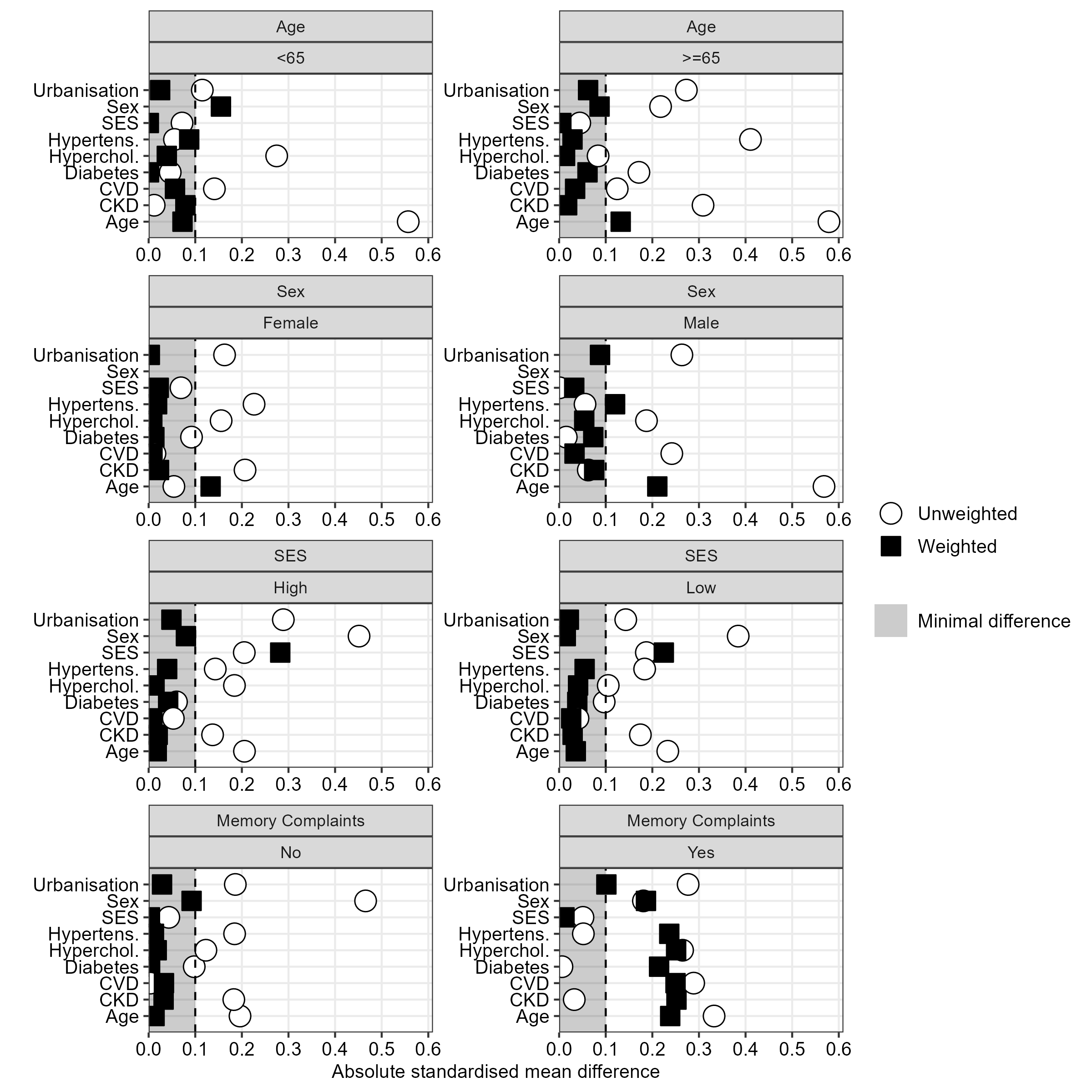

**Supplemental Figure 2**: Standardised mean differences in demographics and cardiovascular subgroups in various subgroups defined by age, sex, SES and memory complaints

Variables were ordered alphabetically. A standardised mean difference of less than 0.1 is seen as negligible. Abbreviations: SES = socio-economic status, CVD = cardiovascular disease, CKD = chronic kidney disease, hyperchol. = hypercholesterolaemia

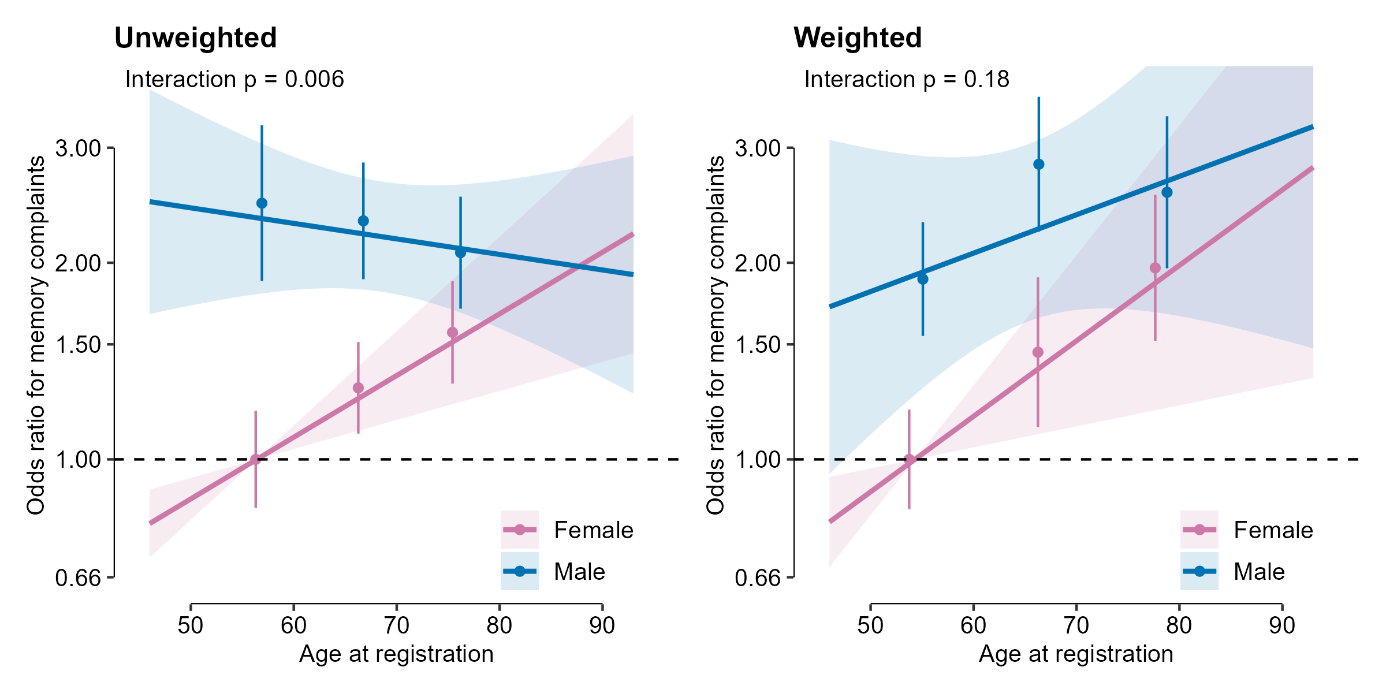

**Supplemental Figure 3**: Association between visiting a physician for memory complaints and age stratified by sex without covariate adjustment in the regression model

Odds per tertile plotted at the mean age in the category. Continuous lines started at the mean age of lowest tertile in women. Interaction test shown. Y-axis log transformed.

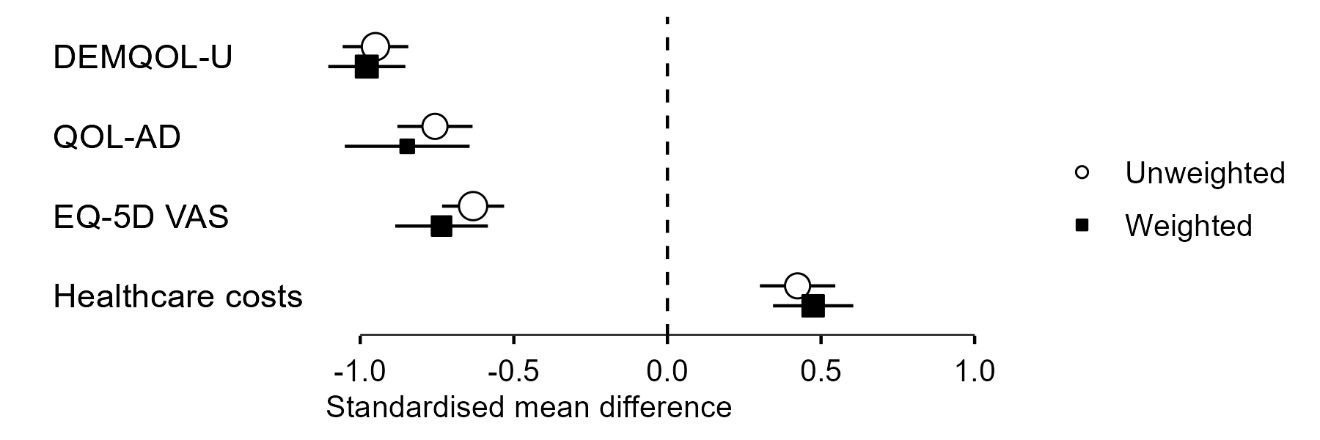

**Supplemental Figure 4**: Standardised beta-coefficients comparing quality of life and healthcare costs for those who visited a physician for memory complaints with those who did not

The lines indicate the 95% confidence intervals surrounding the point estimates. Standardised mean differences were constructed for the quality of life measures by dividing the regression coefficients by the standard deviation of outcome (DEMQOL-U = 2.30; QOL-AD = 5.95; EQ-5D VAS = 15.38). For the healthcare costs, the marginal mean difference in healthcare costs based on the regression model was divided by the standard deviation of the weighted outcome (healthcare costs = €8,586). The size of the point estimates was scaled to the inverse of the variance. Variables were ordered vertically from highest to lowest point estimate.

Abbreviations: DEMQOL-U = Dementia-Related Quality of Life Utility, QOL-AD = Quality of Life in Alzheimer’s Disease.

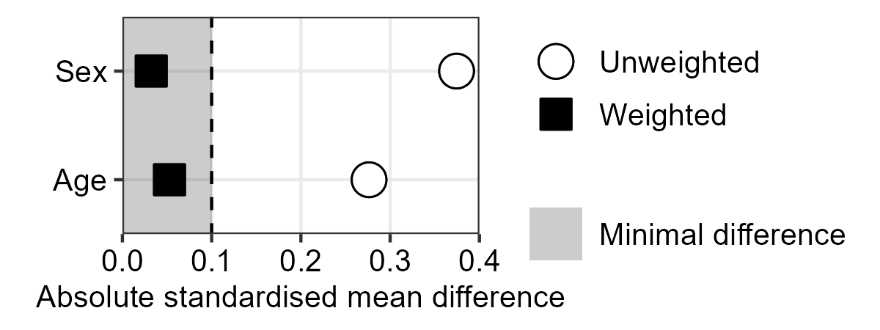

**Supplemental Figure 5**: Standardised mean difference in age and sex between ARN and the Dutch population PHARMO with weights and without weights

A standardised mean difference of less than 0.1 is seen as negligible. Abbreviations: SES = socio-economic status, CVD = cardiovascular disease, CKD = chronic kidney disease, hyperchol. = hypercholesterolaemia

**Supplemental table 1**: ICPC codes and ATC-codes used to identify cardiovascular comorbidities in the PHARMO Data Network

|  | ICPC | ATC |
| --- | --- | --- |
| Cerebrovascular Disease | K74, K75, K76, K77, K89, K90, K91 |  |
| Chronic Kidney Disease | U99.01 |  |
| Diabetes | T90 |  |
| Hypertension | K85, K86, K87 | C02, C03, C07, C08, C09 |
| Hypercholesterolaemia | T93 | C10AA |

Abbreviations: ICPC = International Classification of Primary Care, ATC-code = Anatomical Therapeutic Chemical code.

**Supplemental table 2**: Percentage of missing information for each variable

|  | Missing values, n (%) |
| --- | --- |
| Age at baseline | 0 (0.0%) |
| Sex | 0 (0.0%) |
| Postal code derived SES | 0 (0.0%) |
| Postal code derived rurality | 0 (0.0%) |
| Visited physician for memory complaints | 2 (0.0%) |
| **Self-reported cardiovascular risk factors and comorbidities** | |
| CVD | 1717 (34.4%) |
| CKD | 1771 (35.5%) |
| Diabetes | 1897 (38.0%) |
| Hypercholesterolaemia | 2005 (40.2%) |
| Hypertension | 2456 (49.2%) |
| **Patient reported outcomes** | |
| EQ5D VAS | 1943 (38.9%) |
| EQ5D index | 1859 (37.3%) |
| QOL-AD index | 2608 (52.3%) |
| DEMQOL-U index | 1832 (36.7%) |

Abbreviations: SES = socio-economic status, CVD = cardiovascular disease, CKD = chronic kidney disease, QOL-AD = Quality of Life in Alzheimer’s Disease, DEMQOL-U = Dementia-Related Quality of Life Utility
